# Where Does the Time Go? A mixed-methods study of acute stroke care before telestroke implementation

**DOI:** 10.64898/2026.12.23.26370940

**Authors:** Catherine Jurd, Inga Young, Tom Palmer, Bridget Honan

## Abstract

**Objective:** To describe acute stroke care before telestroke implementation in a rural emergency department and identify targets for future quality improvement.

**Methods:** Potential stroke encounters were identified from emergency department diagnosis codes, then medical records were reviewed to confirm eligibility. Explicit documentation of last known well, premorbid modified Rankin Scale and National Institutes of Health Stroke Scale was used as a proxy for structured assessment; free text supported retrospective classification when these fields were absent. Prespecified focused review examined delays to non-contrast computed tomography acquisition, final radiologist reporting and intravenous thrombolysis in patients who appeared potentially eligible. A pre-implementation staff survey assessed perceived barriers, anticipated benefits, training needs and confidence.

**Design:** Mixed-methods observational study comprising a 12-month retrospective cohort and cross-sectional staff survey.

**Setting:** A small rural Queensland hospital with local computed tomography but no on-site neurologist or stroke unit.

**Participants:** Adults with an emergency department diagnosis of transient ischaemic attack or stroke in 2025 (n = 118), and 40 staff.

**Main outcome measures:** Documented assessment; neuroimaging and reporting times; reperfusion and transfer; focused-review findings; and staff-reported barriers.

**Results:** LKW, mRS and NIHSS were explicitly documented in 65.3%, 15.3% and 42.4%, respectively. Non-contrast computed tomography was recorded for 117/118 encounters; 62/117 (53.0%) were imaged ≤60 minutes after arrival. Median acquisition-to-final-report time was 58 minutes (interquartile range 45-80); 63/117 (53.8%) had a final report ≤60 minutes. All six thrombolysis-treated patients had initial imaging ≤20 minutes, but median door-to-needle time was 107 minutes. Specialist access and communication were the most frequent staff-reported barriers (70.0% each).

**Conclusions:** Likely reperfusion candidates were prioritised for imaging, but post-imaging decisions were delayed. Structured assessment documentation, rapid radiologist reporting and specialist escalation, practical training and prospective monitoring are priority targets for telestroke implementation.

*What is already known on this subject:*

- Rural Australians have poorer access to specialist stroke care and reperfusion therapy than metropolitan populations.
- Telestroke can extend stroke expertise to rural hospitals, but its effect depends on local workflow, imaging access and staff readiness.

*What this paper adds:*

- Almost all adults with coded stroke-spectrum diagnoses received non-contrast computed tomography, but only 53.0% were imaged ≤60 minutes after arrival.
- Only 53.8% had a final radiologist report ≤60 minutes after image acquisition, showing that delay also occurred after scanning.
- Documentation of last known well, premorbid function and neurological severity—used as proxy measures of assessment—was incomplete; treated cases suggest delay was concentrated after rapid initial imaging.

## Introduction

Stroke outcomes depend on prompt recognition, urgent neuroimaging and timely reperfusion. The Australian Stroke Clinical Care Standard identifies early assessment, urgent brain imaging, intravenous thrombolysis (IVT) and transfer for endovascular thrombectomy (EVT) as core elements of care.[1] Delivering these processes is more difficult in rural hospitals, where access to stroke specialists, dedicated stroke units and advanced neurovascular services is less consistent.[2,3] Australian studies have documented regional variation in acute and community stroke care, including gaps in timely imaging and thrombolysis.[16,17]

Telestroke links rural clinicians with stroke neurologists for real-time assessment, image review and treatment advice. Australian and regional programs have improved access to specialist input, increased reperfusion treatment and shortened some treatment intervals.[4–7,19] However, technology alone does not guarantee faster care: established rural networks have reported persistent door-to-image and door-to-decision delays, supporting structured education, workflow redesign and performance feedback.[18] International guidance likewise emphasises that telemedicine should sit within protocols for rapid imaging, treatment and transfer rather than operate as a stand-alone technology.[11,12,21]

Evidence from large networks does not fully describe the constraints of small, low-volume emergency departments (EDs). Recognition of mild, resolving or posterior-circulation presentations, imaging and reporting workflows, retrieval logistics and confidence with reperfusion decisions may all affect care. Surveys of rural clinicians have also identified limited experience, uncertainty about thrombolysis and access to specialist support as barriers.[20] A site-specific baseline can identify processes that telestroke might influence and constraints that require additional local responses.

This study examined acute stroke care in a rural Queensland ED before introduction of the Queensland Telestroke Service (QTS). It aimed to describe the patient cohort and care processes, assess alignment with national stroke care standards and selected time-based benchmarks, examine clinical factors associated with delayed non-contrast computed tomography (NCCT), and describe staff perceptions of current care and implementation needs. The purpose was to identify targets for future quality improvement and establish a baseline for post-implementation evaluation.

## Methods

### Study design and setting

This mixed-methods observational study comprised a 12-month retrospective cohort and a cross-sectional staff survey. It was undertaken at a small rural Queensland hospital with local computed tomography (CT), but no on-site neurologist or dedicated stroke unit. Medical-imaging staff were routinely on site from 08:00 to 20:00 daily and available through an after-hours process. The QTS commenced at the site in April 2026. Reporting was informed by the STROBE statement and the RECORD extension for studies using routinely collected health data.[9,10]

### Cohort and outcomes

ED encounters from 1 January to 31 December 2025 were eligible when the patient was aged ≥18 years and had a final ED diagnosis of transient ischaemic attack (TIA) or stroke. Clinical records and imaging-system data were reviewed using a standardised collection tool. Outcomes included documentation of last known well (LKW), premorbid modified Rankin Scale (mRS) and National Institutes of Health Stroke Scale (NIHSS); NCCT and CT angiography (CTA) use; door-to-NCCT and NCCT-to-final-radiologist-report intervals; IVT, door-to-needle time and serious adverse events; EVT transfer and door-in–door-out time; disposition; and ED length of stay. Explicit documentation of LKW, mRS and NIHSS was used as a pragmatic proxy for completion of these assessments. NCCT acquisition ≤60 minutes and IVT ≤60 minutes after physical ED arrival were prespecified process benchmarks. Detailed definitions and handling of incomplete documentation are provided in Appendix 1.

### Focused review

Focused review was restricted to three potential delay points in time-critical stroke care. First, delayed NCCT acquisition was reviewed when a patient with NIHSS ≥5 or a disabling deficit had door-to-NCCT >60 minutes. Second, delayed reporting was reviewed when the interval from NCCT acquisition to the final radiologist report exceeded 60 minutes in a potentially time-critical presentation. Third, delay to IVT was reviewed in patients who appeared potentially eligible: LKW-to-arrival <4.5 hours, premorbid mRS 0–2 and NIHSS >4 or a potentially disabling deficit at ED assessment. This IVT review included untreated patients to assess possible non-treatment and IVT-treated patients to locate delay between arrival, imaging, specialist decision and treatment. Review considered whether delay or non-treatment had a documented clinical justification and where potentially modifiable delay occurred. Further abstraction fields and classification procedures are in Appendix 1.

### Staff survey and analysis

An anonymous, investigator-developed Microsoft Forms survey was offered by convenience sampling to medical, nursing and medical-imaging staff involved in emergency stroke care from 26 February to 26 March 2026. Invitations were distributed by email, QR code, staff meetings and departmental social-media channels. Completion indicated consent. The survey examined current care, barriers, anticipated benefits, training needs and confidence using telestroke. Continuous variables were summarised using medians and interquartile ranges (IQRs), and categorical variables using available-case counts and percentages. Exploratory associations with NCCT delay were assessed with Fisher exact tests and complete-case logistic regression; methods are detailed in Appendix 1. Survey free text was grouped into descriptive content categories.

### Ethics

The project was reviewed by the Darling Downs Human Research Ethics Committee and granted exemption from full review as a service-evaluation activity. Clinical data were analysed in deidentified form. Survey participation was voluntary and anonymous.

## Results

### Baseline and demographic characteristics

The diagnosis-code search identified 134 ED encounters. Sixteen were excluded, leaving 118 adult encounters: 59 (50.0%) TIAs, 18 (15.3%) ischaemic strokes, nine (7.6%) intracerebral haemorrhages and 32 (27.1%) strokes of unspecified subtype (Figure 1). Median age was 72 years (IQR 61–79), 53 (44.9%) patients were female and 88 (74.6%) arrived by ambulance. Seventy-six (64.4%) were assigned Australasian Triage Scale (ATS) category 1 or 2 (Table 1).

**Table 1.** Baseline characteristics.

| **Domain** | **Characteristic** | **Result** |
|---|---|---|
| **Cohort size and demographics** | Number of encounters | 118 |
|  | Age, median (IQR), years | 72 (61–79) |
|  | Female | 53/118 (44.9%) |
| **Arrival and triage** | Arrival by ambulance | 88/118 (74.6%) |
|  | ATS category 1–2 | 76/118 (64.4%) |
|  | ATS category 3–5 | 42/118 (35.6%) |
|  | Arrival during routine imaging hours | 91/118 (77.1%) |
| **Disposition** | Admitted locally | 39/118 (33.1%) |
|  | Interhospital transfer | 17/118 (14.4%) |
|  | Emergency short-stay unit | 17/118 (14.4%) |
|  | Discharged directly from ED | 45/118 (38.1%) |
| **Emergency department stay** | ED length of stay, median (IQR), hours | 7.0 (4.5–13.1) |

ATS, Australasian Triage Scale; ED, emergency department; IQR, interquartile range.

**Figure 1.**
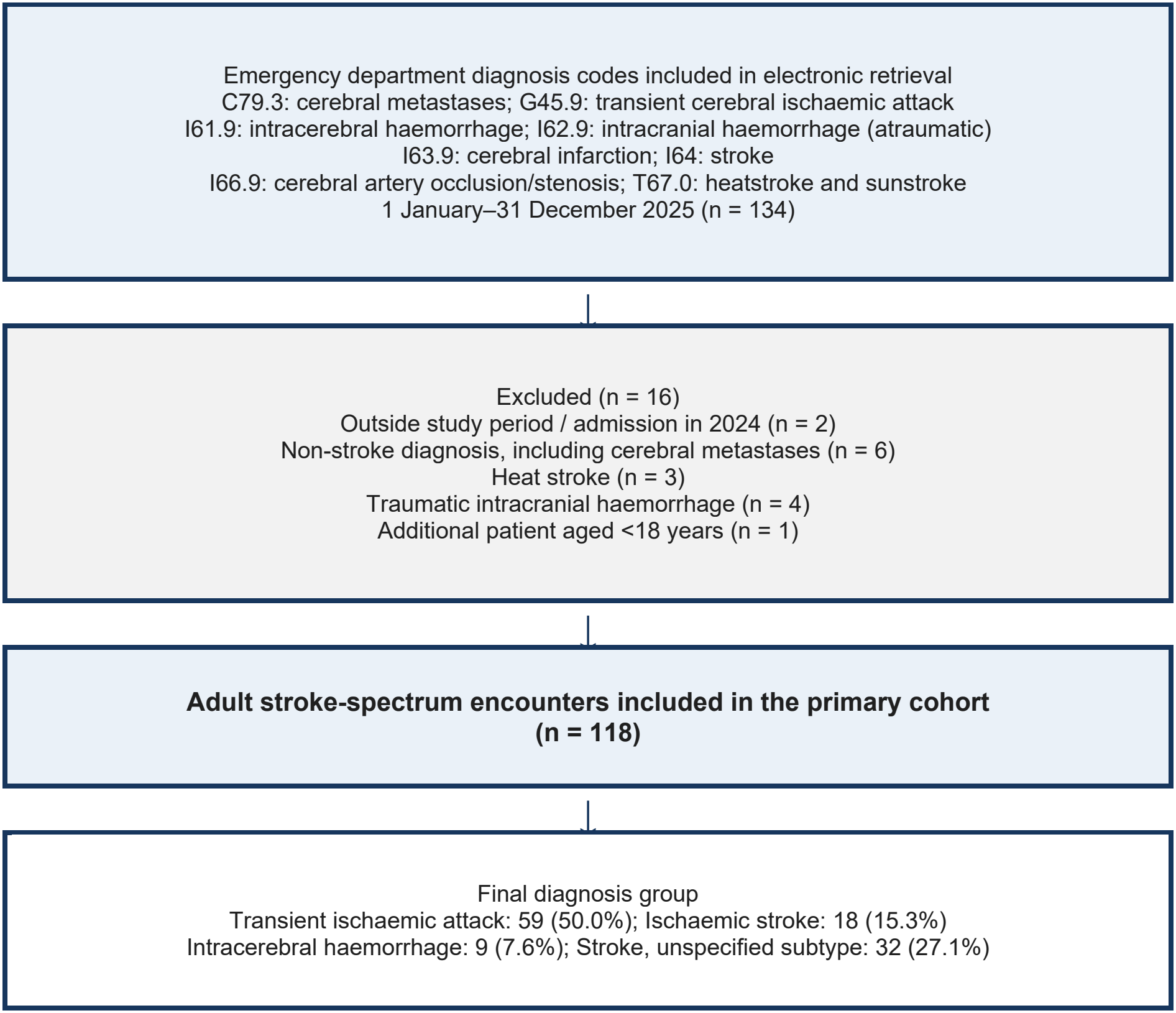
Cohort identification and exclusions.

Thirty-nine patients (33.1%) were admitted locally, 17 (14.4%) were transferred, 17 (14.4%) were managed in the emergency short-stay unit and 45 (38.1%) were discharged directly from the ED. Of those discharged, 37/45 (82.2%) had a final TIA diagnosis. Median ED length of stay was 7.0 hours (IQR 4.5–13.1).

### Documentation of hyperacute assessment

Using documentation as a proxy for structured assessment, LKW was explicitly recorded in 77/118 encounters (65.3%) and could be estimated from medical-record free text in a further 33 (28.0%). Premorbid mRS was explicitly documented in 18/118 (15.3%) and estimated in 51 (43.2%). A numeric NIHSS was documented in 50/118 (42.4%); the deficit at ED assessment could be classified from free text in a further 64 (54.2%) (Table 2).

**Table 2.** Documentation and retrospective classification of hyperacute assessment.

| **Domain** | **Measure** | **Result** |
|---|---|---|
| **Last known well** | LKW clearly documented | 77/118 (65.3%) |
|  | LKW estimated from free text | 33/118 (28.0%) |
|  | LKW documented or estimated | 110/118 (93.2%) |
|  | LKW-to-arrival <4.5 hours | 64/110 (58.2%) |
|  | LKW-to-arrival 4.5–9 hours | 15/110 (13.6%) |
|  | LKW-to-arrival 9–24 hours | 14/110 (12.7%) |
|  | LKW-to-arrival >24 hours | 17/110 (15.5%) |
| **Premorbid functional status** | Premorbid mRS clearly documented | 18/118 (15.3%) |
|  | Premorbid mRS estimated from free text | 51/118 (43.2%) |
|  | Premorbid mRS documented or estimated | 69/118 (58.5%) |
|  | mRS 0–2 | 56/69 (81.2%) |
|  | mRS 3–5 | 13/69 (18.8%) |
| **Acute neurological deficit** | Numeric NIHSS clearly documented | 50/118 (42.4%) |
|  | Deficit category estimated from free text | 64/118 (54.2%) |
|  | Deficit category documented or estimated | 114/118 (96.6%) |
|  | NIHSS <5 or non-disabling at ED assessment | 81/114 (71.1%) |
|  | NIHSS ≥5 or disabling at ED assessment | 33/114 (28.9%) |

ED, emergency department; LKW, last known well; mRS, modified Rankin Scale; NIHSS, National Institutes of Health Stroke Scale.

### Neuroimaging and reporting

After timestamp reconciliation, NCCT was recorded for 117/118 encounters. Median door-to-NCCT was 57 minutes (IQR 24–131), and 62/117 (53.0%) were imaged ≤60 minutes. The median interval from acquisition to the final radiologist report was 58 minutes (IQR 45–80), and 63/117 (53.8%) had a final report ≤60 minutes after acquisition. CTA was recorded for 92/118 encounters (78.0%), and CTP was recorded for 31/118 encounters (26.3%) (Table 3).

**Table 3.**
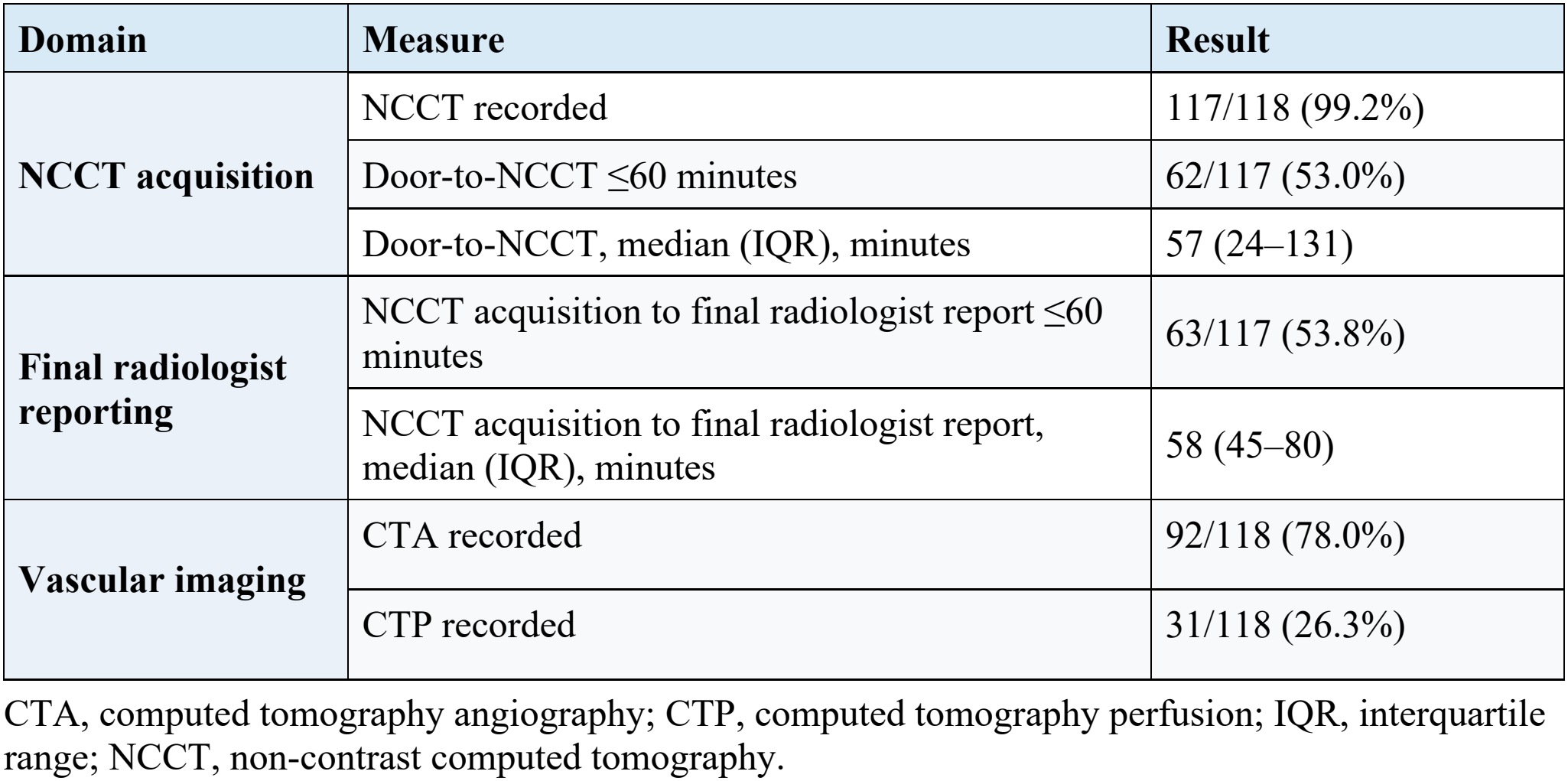
Neuroimaging.

| **Domain** | **Measure** | **Result** |
|---|---|---|
| **NCCT acquisition** | NCCT recorded | 117/118 (99.2%) |
|  | Door-to-NCCT ≤60 minutes | 62/117 (53.0%) |
|  | Door-to-NCCT, median (IQR), minutes | 57 (24–131) |
| **Final radiologist reporting** | NCCT acquisition to final radiologist report ≤60 minutes | 63/117 (53.8%) |
|  | NCCT acquisition to final radiologist report, median (IQR), minutes | 58 (45–80) |
| **Vascular imaging** | CTA recorded | 92/118 (78.0%) |
|  | CTP recorded | 31/118 (26.3%) |

CTA, computed tomography angiography; CTP, computed tomography perfusion; IQR, interquartile range; NCCT, non-contrast computed tomography.

NCCT occurred ≤60 minutes in 35/80 (43.8%) presentations with NIHSS <5 or a non-disabling deficit and in 25/33 (75.8%) with NIHSS ≥5 or a disabling deficit. Low-score or non-disabling presentations had higher odds of delay (unadjusted odds ratio [OR] 4.02, 95% confidence interval [CI] 1.62–9.99; adjusted OR 4.43, 95% CI 1.73–11.39; p = 0.002). Arrival outside routine imaging hours, LKW ≥4.5 hours and mRS 3–5 were not associated with delay. Eight encounters with a disabling deficit or NIHSS ≥5 had door-to-NCCT >60 minutes. Focused review showed that urgent stabilisation or sedation preceded imaging in some cases, however available documentation did not always permit identification of definitive cause of delay.

### Reperfusion and transfer

Six patients received IVT. All six underwent initial NCCT ≤20 minutes after arrival. Door-to-needle time was available for five and had a median of 107 minutes (IQR 64–160). One patient received IVT ≤60 minutes. One serious adverse event was recorded. Two patients were transferred for EVT; median door-in–door-out time was 169 minutes (IQR 144–193) (Table 4).

**Table 4.** Reperfusion and transfer.

| **Domain** | **Measure** | **Result** |
|---|---|---|
| **Intravenous thrombolysis** | IVT received | 6 |
|  | Door-to-needle, median (IQR), minutes | 107 (64–160); n = 5 |
|  | Door-to-needle ≤60 minutes | 1/6 (16.7%) |
|  | Serious adverse event after IVT | 1/6 (16.7%) |
| **Endovascular thrombectomy transfer** | Transferred for EVT | 2 |
|  | Door-in–door-out, median (IQR), minutes | 169 (144–193); n = 2 |

EVT, endovascular thrombectomy; IQR, interquartile range; IVT, intravenous thrombolysis.

Focused review of patients who appeared potentially eligible for IVT did not identify an encounter in which IVT was clearly indicated but omitted. Documented or inferred reasons for non-treatment included improving or resolved deficits, low or non-disabling deficits, contraindications and specialist advice against treatment. One posterior-circulation ischaemic stroke had substantial delays across assessment, NCCT acquisition, final reporting and serial specialist consultation. Review of IVT-treated cases identified delay after imaging while definitive specialist advice and treatment decisions were obtained.

### Staff survey

Forty staff responded: 26 nurses (65.0%), 13 doctors (32.5%) and one radiographer (2.5%). Twenty-one (52.5%) were unfamiliar with telestroke. Limited specialist access and communication difficulty were each selected by 28/40 (70.0%); 27/40 (67.5%) reported delay initiating treatment. Most expected telestroke to support faster diagnosis and treatment (90.0%), improve patient outcomes (87.5%) and improve specialist access (87.5%). Among 39 respondents to the training item, hands-on training was most frequently selected (69.2%). Twenty-one of 39 (53.8%) were confident they could use telestroke, whereas 18 (46.2%) were unsure or not confident (Table 5).

**Table 5.**
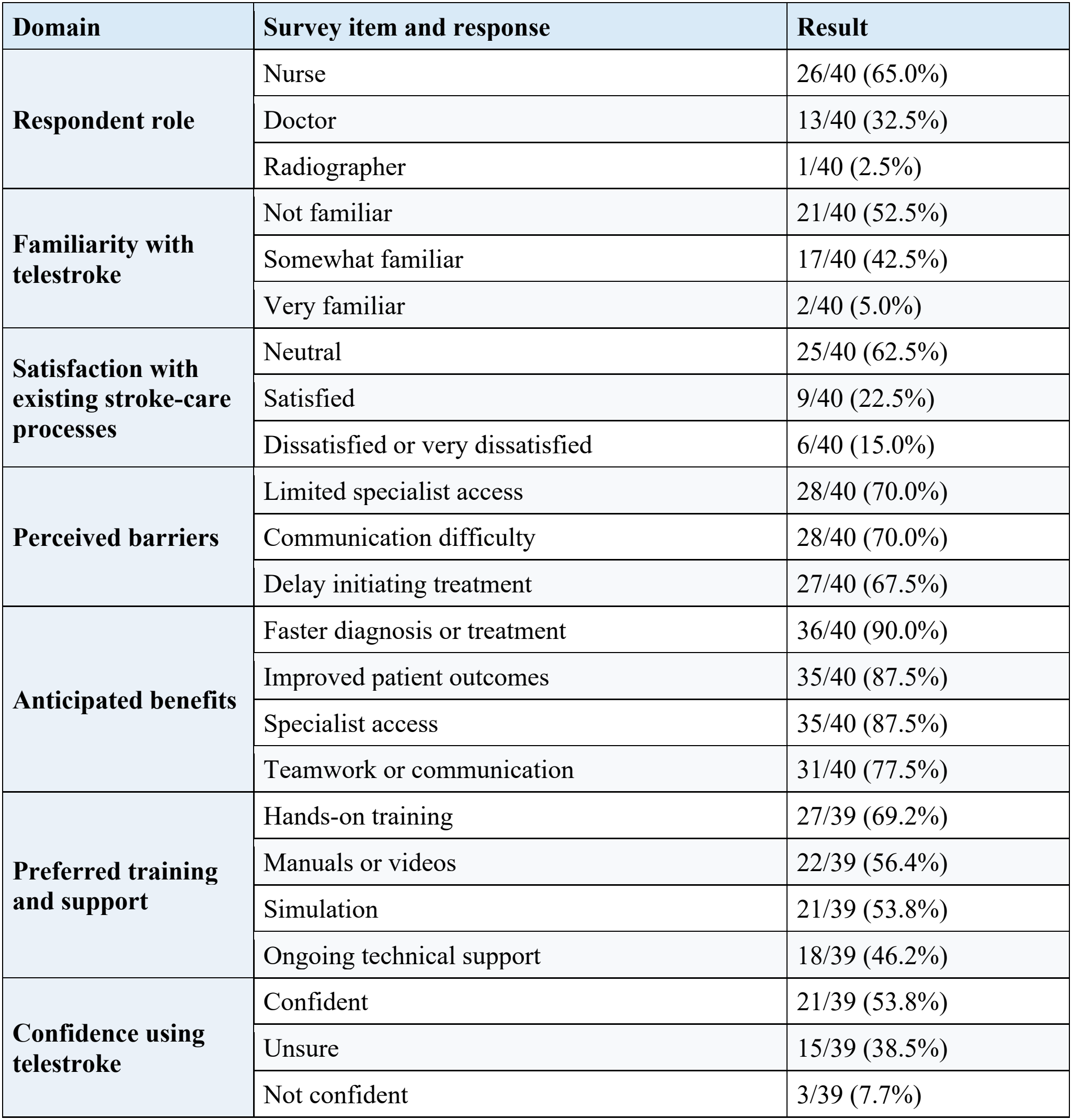
Pre-implementation staff survey.

Free-text responses described inconsistent imaging requests, uncertainty about imaging while awaiting advice, variation associated with clinician experience and the burden of coordinating care by telephone. Respondents wanted a standardised pathway, practical training, simulation, concise reference material and ongoing technical support.

## Discussion

In this rural ED cohort, NCCT was almost universal, but only 53.0% of patients were imaged ≤60 minutes after arrival and only 53.8% had a final radiologist report ≤60 minutes after acquisition. Documentation of LKW, premorbid function and neurological severity was incomplete. All six IVT-treated patients underwent NCCT ≤20 minutes after arrival, yet the median door-to-needle interval was 107 minutes. Together with focused review that found no case in which IVT was clearly indicated but omitted, this pattern suggests that likely reperfusion candidates were generally recognised and prioritised for imaging, with a more apparent bottleneck after imaging while definitive advice and treatment decisions were obtained. Staff identified specialist access, communication and treatment initiation as their principal difficulties. These findings identify targets for QTS implementation: a framework for structured assessment and documentation, explicit activation and imaging criteria, rapid image interpretation and specialist escalation, defined decision and transfer responsibilities, and practical multidisciplinary training.

The imaging findings are broadly consistent with other Australian rural data while highlighting substantial within-setting variation. In four rural Queensland hospitals, Arnold et al. reported that 63% of patients at hospitals with on-site CT were scanned within 60 minutes, with a median door-to-scan interval of 42 minutes; performance was markedly worse without on-site CT.[22] A regional Victorian review similarly found universal imaging within 24 hours but ongoing gaps in early imaging and thrombolysis timeliness.[17] The present hospital had on-site CT and near-universal imaging, yet only about half met the 60-minute benchmark. Physical availability of CT was therefore necessary but insufficient: recognition, prioritisation, access to radiography, transport within the hospital and competing clinical tasks remained relevant potential contributors.

The association between low-score or non-disabling presentations and delayed NCCT should not be interpreted simply as under-triage. Mild, resolving, atypical and posterior-circulation strokes can be under-recognised, yet half the cohort had a final TIA diagnosis, and some patients had resolved symptoms, late presentation, comorbidity or contraindications that reduced the expected benefit of a hyperacute pathway. Decisions about thrombolysis can also differ between emergency physicians and teleneurologists, particularly in borderline presentations.[8] The focused review found that urgent stabilisation or sedation sometimes appropriately preceded imaging. Rural stroke guidance supports protocols that identify time-critical candidates without removing clinical judgement.[1,11] An equally important balancing risk is overtriage: indiscriminate hyperacute activation may expose patients unlikely to benefit to low-value imaging or transfer and divert scarce ED, radiography and retrieval capacity from other patients. The goal should therefore be reliable identification and rapid escalation of patients for whom urgent imaging or reperfusion assessment could change management—not universal activation for every coded TIA or stroke encounter—with the rationale for an alternative pathway documented.

Arrival outside routine imaging hours was not associated with delay, suggesting that the after-hours staffing model alone did not explain performance. Delay after scanning was similarly important: the upper quartile for acquisition-to-final-report time exceeded 80 minutes. In a hospital without on-site stroke expertise, a delayed definitive report may postpone diagnostic certainty or specialist treatment decisions even when image acquisition is timely. This interpretation is consistent with Australian telestroke data showing that door-to-decision delays can persist even after network implementation and may not improve through accumulated experience alone.[18] The final-report timestamp cannot show whether ED clinicians or specialists viewed images earlier or received a preliminary verbal result. Post-implementation monitoring should therefore distinguish acquisition, first image interpretation, preliminary communication, final report and definitive treatment decision.

The slow door-to-needle times despite rapid initial NCCT in all IVT-treated cases locate an important gap downstream of imaging. Similar delays have been reported in regional Australian care: Yang and Islam found that none of the thrombolysed patients in their regional cohort received treatment within 60 minutes.[17] Conversely, implementation of a sustainable regional telestroke network in New Zealand reduced mean door-to-needle time from 79.6 to 62.7 minutes and increased thrombolysis, illustrating that coordinated service design can improve treatment delivery.[19] Telestroke may shorten the interval to an accountable specialist decision and reduce serial referral, but it cannot by itself resolve retrieval availability, patient stabilisation or all transfer delays. Quality frameworks recommend measuring the full pathway, including consultation response, treatment, transfer and reasons for non-treatment.[1,12] Given the small annual number of reperfusion cases, case-level review over multiple years may be more informative than quantitative data analysis.

Structured documentation is a practical and measurable target and a feasible surrogate for assessment in a retrospective study. Retrospective interpretation of free text made most encounters classifiable, but it is not equivalent to having LKW, premorbid mRS and neurological severity available when time-critical treatment is considered. Conversely, an absent field cannot establish that clinicians failed to assess it. A concise stroke assessment embedded in the ED pathway would improve communication with the telestroke neurologist and make subsequent review more reproducible. National standards explicitly recommend documenting why time-critical therapy is not provided and monitoring local barriers.[1]

The survey strengthens the interpretation of the clinical data by identifying the workflow in which delay occurred. Respondents described the same issues seen in chart review: difficulty obtaining specialist advice, communication burden, uncertain imaging decisions and variable confidence with hyperacute stroke management. These findings accord with earlier Australian work in which rural clinicians identified limited experience, organisational support and access to expert advice as barriers to thrombolysis.[20] Research on telestroke implementation has found that uptake and sustainability depend on clinical and technical training, accessible protocols, local nurse and medical champions, ongoing support, performance feedback and relationships between originating and specialist sites.[13–15,21] Current rural stroke guidance similarly recommends simulation, standardised transfer processes, mentorship and locally owned quality-improvement systems.[11] The implementation response should therefore extend beyond videoconferencing technology.

A prospective QTS evaluation should retain local ownership of process data while using statewide expertise and common definitions for benchmarking. Core measures should include pathway activation; documentation of LKW, mRS and NIHSS as proxy measures of structured assessment; door-to-NCCT; time to first image interpretation and final report; time to specialist response and decision; IVT and EVT-transfer intervals; and documented reasons for non-treatment. Alignment with Australian Stroke Clinical Registry measures would improve comparability. Patient-centred outcomes and balancing measures should include disability, mortality, patient experience, imaging workload, staff burden, unnecessary transfer, ED crowding and effects on non-stroke care.

Teamwork, confidence and local improvement culture are also relevant implementation outcomes for a low-volume service. Telestroke infrastructure surveys show that hospitals particularly value guidance on process measurement, use of performance indicators and feedback to clinicians.[15]

### Strengths and limitations

Strengths include reconciliation of clinical and imaging timestamps, predefined focused review of clinically important cases, and integration of record-based findings with staff perceptions. The study also established transparent definitions that can be reused after implementation.

Several limitations apply. Final ED diagnosis codes were used for case ascertainment, so the cohort does not represent all patients initially assessed for suspected stroke and excludes stroke mimics that may have appropriately activated a hyperacute pathway. Documentation of LKW, mRS and NIHSS was only a proxy for assessment: missing documentation may represent either an omitted assessment or an assessment that was not recorded. Retrospective estimates of LKW, premorbid function and deficit severity may also be misclassified. Focused review was constrained by the completeness and timing of documentation and could not always determine whether delay was clinically justified.

Final-report time did not capture preliminary or direct image review. The survey used convenience sampling, had no calculable response rate, was dominated by nursing respondents and used an investigator-developed instrument without validation; brief free text supported descriptive content analysis rather than thematic saturation.

This was a small, single-centre study. Reperfusion estimates are imprecise, and exploratory associations may be confounded by diagnostic certainty, comorbidity, severity and competing ED priorities. The study examined processes and staff perceptions rather than patient-centred outcomes or cost-effectiveness. Faster imaging, reporting and more complete documentation are plausible enabling steps, but this study cannot show that changing them will improve outcomes in a low-volume rural ED or avoid displacement of care for other patients.

## Conclusion

Before telestroke implementation in a small rural ED, NCCT was obtained for almost all adults with coded stroke-spectrum diagnoses. Likely reperfusion candidates appeared to be prioritised for imaging, but final radiologist reporting and post-imaging treatment decisions were frequently delayed. Documentation of LKW, mRS and NIHSS was inconsistent, and staff reported difficulty accessing specialist advice and coordinating treatment. These findings support implementation of QTS within a defined local pathway that combines structured assessment and documentation, rapid imaging and image communication, a clear specialist entry point, explicit treatment and transfer responsibilities, and multidisciplinary training. Prospective evaluation should test whether these process changes improve patient-centred outcomes without increasing low-value imaging, transfer or burden on other emergency care.

## Data Availability

All data produced in the present study are available upon reasonable request to the authors.

## Acknowledgements

The authors thank the medical, nursing and medical-imaging staff who contributed to the study and participated in the pre-implementation survey.

## Appendix 1. Detailed methods

### Setting and cohort eligibility

The study hospital is a small rural public hospital in Queensland, Australia. The ED manages approximately 24,000 presentations annually for a geographically dispersed population. Care was provided by emergency physicians, rural generalists and junior medical officers. CT was available locally, but there was no on-site neurologist or dedicated stroke unit. Patients requiring advanced neurovascular care were referred to tertiary stroke services through established specialist and retrieval pathways.

Routinely coded ED encounters from 1 January to 31 December 2025 were screened. Eligible patients were aged ≥18 years and had a final diagnosis of TIA, cerebral infarction or cerebral arterial occlusion/stenosis, intracerebral haemorrhage, or stroke without a specified subtype. Cerebral infarction and cerebral arterial occlusion/stenosis were classified as ischaemic stroke. Heat stroke, traumatic intracranial haemorrhage, other non-stroke diagnoses and patients aged <18 years were excluded. Case ascertainment therefore represented confirmed or coded stroke-spectrum encounters rather than all patients initially assessed for suspected stroke.

Variables included demographics, arrival mode and time, ATS category, diagnosis, LKW, premorbid function, neurological deficit, neuroimaging and report times, reperfusion treatment, serious adverse events, interhospital transfer, disposition and ED length of stay.

### Imaging definitions and timestamp reconciliation

Presentation during routine imaging hours was defined as arrival from 08:00 to before 20:00. Door-to-NCCT was measured from physical ED arrival to NCCT acquisition; values from 0 to 1,440 minutes were accepted. Imaging-system records with apparent negative intervals were reviewed against ambulance pre-notification, triage and imaging records. Where imaging-system pre-registration preceded physical arrival, the verified ED arrival or triage time was used. For patients taken directly from the ambulance to imaging, scan commencement was used as a conservative proxy when no earlier reliable arrival time was available. NCCT-to-report time was measured from acquisition to final radiologist report authorisation. This did not capture preliminary, verbal or direct clinician interpretation.

### Incomplete documentation and retrospective classification

Missing values were retained and continuous time variables were not imputed. LKW, premorbid mRS and acute deficit severity were classified as explicitly documented, retrospectively estimable from the medical-record narrative, or unavailable. The frequency of explicit documentation was used as a pragmatic surrogate for structured assessment because the retrospective record could not establish whether an undocumented assessment had nevertheless occurred. LKW estimates used last witnessed normal time, symptom discovery, wake-up symptoms and reported symptom duration. The interval was measured to ED arrival, not to clinician assessment. Premorbid mRS was estimated conservatively from usual mobility, activities of daily living and independence. Residence in residential aged care alone did not determine mRS. A recorded borderline value of 2–3 was grouped with mRS 3–5.

A numeric NIHSS was classified as documented. When absent, the deficit present at ED assessment was categorised from free text as NIHSS <5/non-disabling versus NIHSS ≥5/disabling. Fully resolved symptoms were non-disabling at assessment. Potentially disabling language, visual, motor, gait or coordination deficits were retained as disabling even when a low numerical score might underrepresent functional impact. These estimates improved descriptive ascertainment but were not considered equivalent to contemporaneous structured assessment.

### Focused case selection and chart abstraction

Focused chart review examined three prespecified delay types. (1) Delay to NCCT acquisition: cases were selected when door-to-NCCT was >60 minutes in a patient with NIHSS ≥5 or a disabling deficit, when NCCT was not identified, or when the acquisition timestamp was internally inconsistent. (2) Delay to the final radiologist report: cases were selected when NCCT-to-final-report time exceeded 60 minutes in a presentation with potentially time-critical findings or reperfusion relevance. This interval was interpreted cautiously because the available data did not consistently identify earlier preliminary, verbal or direct clinician review. (3) Delay to IVT in patients who appeared potentially eligible: cases met a preliminary screen of LKW-to-arrival <4.5 hours, premorbid mRS 0–2 and NIHSS >4 or a potentially disabling deficit at ED assessment. Borderline low-score posterior-circulation, gait, visual or language presentations were retained when functional impact could have been important. Untreated patients were reviewed for possible missed treatment, and all IVT-treated patients were reviewed to locate delay between arrival, NCCT, specialist advice, definitive decision and administration. EVT transfer measures were abstracted descriptively for the cohort but were not used to select the focused-review sample.

For each selected encounter, investigators abstracted: presenting symptoms and their evolution; exact or estimated LKW and symptom-discovery times; physical ED arrival, triage and any stroke-pathway activation; premorbid function; neurological findings and NIHSS; NCCT/CTA request and acquisition times; preliminary communication and final radiologist-report time where available; first specialist contact, service contacted, advice and time of definitive treatment decision; recorded IVT eligibility, contraindications, patient preference and reason for non-treatment; IVT administration time and adverse events; retrieval referral, acceptance, departure, destination and transfer reason; stabilisation, blood-pressure management, sedation or other clinical tasks preceding imaging; final diagnosis and disposition; and any documentation explaining delay or deviation from the expected pathway.

Review outcomes were classified descriptively as: (1) care consistent with the expected time-critical pathway; (2) delay or non-treatment with a documented clinical justification, such as stabilisation, contraindication, resolved/non-disabling deficit or specialist advice; (3) potentially modifiable delay in recognition, imaging access, image communication, specialist escalation, definitive decision, treatment preparation or transfer coordination; or (4) indeterminate because documentation was insufficient. Review was intended to identify process targets rather than determine negligence or retrospective treatment eligibility with certainty.

### Staff survey procedures

Medical, nursing and medical-imaging staff involved in emergency stroke care were eligible. Invitations were distributed by email, QR code, staff meetings and departmental social-media channels. Completion indicated consent. The number of eligible staff could not be established, so a response rate was not calculated. The survey asked about professional role, familiarity with telestroke, perceptions of current stroke care, barriers, anticipated benefits, training needs and confidence using telestroke. Seven substantive categorical or multiple-response items and optional free-text fields were included.

### Statistical analysis

Continuous variables were summarised as medians and IQRs; categorical variables were reported as counts, available-case denominators and percentages. Exploratory associations with failure to receive NCCT ≤60 minutes were assessed using two-sided Fisher exact tests. ORs described the odds of delay. A complete-case multivariable logistic-regression model included arrival outside versus during routine imaging hours, LKW ≥4.5 versus <4.5 hours, and NIHSS <5/non-disabling versus NIHSS ≥5/disabling. The mRS comparison was examined only in unadjusted analysis because of missingness and small cell counts. CIs were 95%, tests were two-sided, and no adjustment was made for multiple comparisons. Associations were not interpreted causally. Survey responses were summarised descriptively; free text was reviewed inductively and grouped into descriptive content categories.

